# Where Need and Access Diverge: A Spatial Screening Framework for Locating Older Adults’ Service Gaps Across New Jersey Census Tracts

**DOI:** 10.64898/2026.12.09.26370086

**Authors:** Siqi Jiang, Xun Song, Zhi Wei, Ying-Yu Chao, Peijia Zha

**Affiliations:** Ying Wu College of Computing, Department of Computer Science & Statistics, New Jersey Institute of Technology, Newark, NJ, USA; Division of Nursing Science, School of Nursing, Rutgers, the State University of New Jersey, Newark, NJ, USA

**Keywords:** Older adults, Aging in place, Spatial accessibility, Enhanced two-step floating catchment area method, Need–resource mismatch

## Abstract

Aging in place depends on access to nearby health and social services, yet need and access are rarely measured together at fine geographic scales, and county summaries and federal shortage designations can miss local gaps. We developed a tract-level framework for identifying where need and potential access diverge across New Jersey’s 2,181 census tracts. A 14-indicator Need Index was paired with a Resource Index measuring road-network accessibility to six facility, healthcare service, and transit layers, using the enhanced two-step floating catchment area method. Mismatch was examined from three spatial perspectives: within tracts, relative to neighboring tracts, and as spatial clusters of a relative-deficit Priority score. Need converged with the Social Vulnerability Index (ρ = 0.82) but not with the share of residents aged 65 or older. Need and Resource were positively correlated, so within-tract mismatch was less common than expected under independence. The within-tract and neighborhood screens identified 56 and 114 tracts, respectively, with 30 in common, and most within-tract mismatch tracts lacked federal shortage designations. Priority clustering persisted after covariate adjustment, and only 22% of conditional variance lay between counties. The tracts selected were more sensitive to travel-time specification than to index weighting. Reading mismatch from multiple spatial perspectives can show local planners where, and for which services, assessment should begin.

## Introduction

Adults aged 65 years or older are among the fastest-growing segments of the U.S. population and are projected to number about 73 million, roughly 20% of the population, by 2030 (Kaplan, 2024). This population carries a high burden of chronic disease, disability, and social vulnerability. Most older adults prefer to age in place, which makes access to nearby home health, primary care, and community-based services essential to their health and independence (Owusu et al., 2023). Yet geographic and social barriers intersect to limit access for many older adults (Health Resources and Services Administration [HRSA], 2026). These barriers contribute to functional decline, preventable hospitalizations, and higher costs, underscoring the need for place-based approaches to access and spatial equity (Cheng et al., 2020; Gill et al., 2021).

Addressing these disparities requires knowing where gaps in care exist. For older adults aging in place, providers, services, and transportation needed to reach them are unevenly distributed, resulting in substantial differences in access between neighboring communities in the same county (Zhu et al., 2026). County-level summaries may therefore obscure underserved areas within otherwise well-resourced counties (Pendergrast & Rhubart, 2022). Geographic information systems (GIS) support analysis of healthcare accessibility for older populations (Wang & Liu, 2024), but traditional GIS approaches often rely on fixed geographic units, simple distance measures, and fragmented data, and thus miss transportation barriers, changing care needs, and social context (Taylor et al., 2012; Wang & Liu, 2024).

Beyond these methodological limitations, the measures most often used to identify vulnerable or underserved areas each capture only one side of the problem. The Area Deprivation Index (ADI) ranks neighborhoods by socioeconomic disadvantage (Kind & Buckingham, 2018), and the Social Vulnerability Index (SVI) ranks census tracts on social factors originally selected to guide disaster preparedness and response (Flanagan et al., 2011). Neither index includes the location or availability of health services, and neither was designed with the health and functional needs of older adults. ADI rankings can also be driven largely by home values, which may understate disadvantage in high-cost areas such as New York City and its suburbs (Hannan et al., 2023). On the supply side, HRSA Health Professional Shortage Area (HPSA) and Medically Underserved Area/Population (MUA/P) designations combine provider-to-population ratios with selected socioeconomic and health indicators (HRSA, 2026). They determine eligibility for federal programs, but they are largely binary, are updated irregularly, and rely on provider counts within fixed boundaries rather than on the travel older adults make across those boundaries. In short, need indices identify populations with greater needs without indicating whether services are geographically accessible (Tseng & Wu, 2021), whereas shortage measures identify service gaps without showing whether those gaps affect the populations with the greatest needs.

Methods exist that address parts of this gap. Spatial accessibility methods, such as the two-step floating catchment area (2SFCA) approach and its enhanced versions, account simultaneously for provider availability, population demand, and road-network travel time and can be calculated for census tracts (Kazazi & Li, 2026; Kiani et al., 2021). Bivariate local indicators of spatial association (LISA) can show where high need and low access cluster (Anselin, 1995). These methods, however, are rarely integrated. Evaluating alignment between need and access requires measuring both on the same geographic units, which in practice means combining multiple indicators into composite measures whose stability and validity should be tested through sensitivity and uncertainty analysis (Organisation for Economic Co-operation and Development [OECD] & European Commission, Joint Research Centre [JRC], 2008; Saisana et al., 2005).

This study addresses the lack of a tract-level framework that jointly examines neighborhood vulnerability and older adults’ potential access to multiple types of services and identifies where the two diverge from more than one spatial perspective. The framework is grounded in systems thinking and health equity, two principles central to healthcare research (Moore et al., 2024), and therefore situates community-level vulnerability within the broader service environment in which older adults live. Because the places identified as underserved can depend on how neighborhoods are defined and bounded (Fotheringham & Wong, 1991; Kwan, 2012), we treat the spatial definition of mismatch as information rather than as a nuisance and examine need–resource mismatch within tracts, relative to neighboring tracts, and as spatial clusters of relative deficit. To identify these mismatches in New Jersey, we integrate publicly available population, health, facility, and transportation data using composite indices and spatial accessibility measures. The resulting measures are intended as screening tools that show local planners where and for which services assessment should begin, not as measures of individual unmet need.

New Jersey is a useful setting for this work. It is the most densely populated U.S. state, combines high-cost metropolitan areas with rural counties in the south and northwest, and borders major care markets in New York City and Philadelphia. The study has four objectives. First, we construct a Need Index reflecting neighborhood social and health vulnerability relevant to older adults and a Resource Index representing potential access to healthcare facilities, clinicians, and public transit, and we combine them into a Priority measure of relative deficits and an Alignment Index of need–resource concordance. Second, we identify mismatch from three spatial perspectives by comparing within-tract and neighborhood mismatch screens and mapping spatial clusters of Priority within and across counties. Third, we evaluate the stability and validity of these measures through refitting, alternative weighting and travel specifications, and comparison with the ADI, SVI, county Medicare measures, and HRSA shortage designations. Fourth, we examine whether spatial dependence in Priority persists after covariate adjustment and use a separately fitted random-intercept model to describe how much of its variation lies between rather than within counties.

## Methods

We conducted a cross-sectional ecological study of potential access to services for older adults (aged ≥65 years) across New Jersey’s census tracts. Using publicly available data, we constructed tract-level Need and Resource indices and combined them to summarize need–resource concordance (Alignment) and to rank relative deficits (Priority). We then located mismatch within tracts, relative to neighboring tracts, and through spatial clusters of Priority; evaluated stability, sensitivity to index construction and travel specifications, and agreement with external benchmarks; and examined residual spatial dependence and between-county variation in Priority. Analyses were conducted in Python (Supplementary Methods S4).

### Data sources and integration

The study covered 2,181 New Jersey census tracts, using 2020 tract boundaries from the 2025 TIGER/Line release. Census tracts were the units of index construction and spatial analysis; selected benchmark comparisons were conducted at the county level. Data were grouped by analytic role: Need inputs, Resource inputs, contextual service records, and external benchmarks.

#### Need inputs

The Need Index combined 14 indicators of demographic, socioeconomic, and health-related vulnerability (Table S1). Eleven came from the 2020–2024 American Community Survey (ACS) five-year estimates and covered age composition, poverty, income, education, disability, health insurance, Internet access, older adults living alone, and housing-cost burden. The remaining three were composites of adult crude prevalence estimates from the 2025 CDC PLACES release representing chronic disease, functional limitation, and social risk; each was the arithmetic mean of its component measures. Most indicators describe the general population or all adults, because tract-level ACS estimates for older-adult subgroups often have large margins of error and PLACES estimates are not available by age. The index therefore characterizes neighborhood conditions relevant to older-adult service planning rather than the vulnerability of individual older residents.

#### Resource inputs

The Resource Index comprised six layers (Table S2): 1) the New Jersey (NJ) Department of Health licensed-facility inventory; 2) Health Resources and Services Administration (HRSA) health-center delivery and look-alike sites; 3) Centers for Medicare & Medicaid Services (CMS) nursing homes; 4) CMS hospital, home-health, hospice, long-term-care hospital, and inpatient-rehabilitation facilities; 5) NJ Transit bus and rail stops from static General Transit Feed Specification (GTFS) files; and 6) CMS primary-care clinician practice locations. Facilities that appeared in more than one source were retained in each corresponding layer (Table S2).

Source coordinates were used where available; address-based CMS records were geocoded with the U.S. Census Geocoder, verified against local facility records and official addresses, and assigned to tracts. Each facility and transit stop received an availability weight of one; for the primary-care layer, availability was defined as the number of clinician records at each practice address.

#### Contextual service records

Thirty-seven aging-service locations extracted from an Ocean County resource directory and New Jersey Area Agency on Aging office listings supported quality assurance and contextual review only; because statewide coverage was incomplete, they were excluded from the Resource Index (Table S3).

#### External benchmarks

We compared the indices with the 2023 ADI, the 2022 CDC/ATSDR SVI, HRSA primary-care Health Professional Shortage Area (HPSA) and Medically Underserved Area/Population (MUA/P) designation records, and CMS Original Medicare Geographic Variation measures. ADI and SVI served only as comparison measures and were not used to construct the primary Need Index. HRSA flags represented tract-component records in the downloaded designation files. County Medicare measures came from the 2024 all-age Original Medicare records in the 2014–2024 series and included emergency department visits, acute hospital readmissions, dual eligibility, home health visits, and visits to Federally Qualified Health Centers (FQHCs) or rural health clinics. Tract indices were aggregated to counties using means weighted by the population aged ≥65 years.

#### Missing data and ranking eligibility

Missing Need inputs were replaced with statewide medians. All 2,181 tracts were scored and retained in the spatial neighborhood graph, but tracts with small populations or imputed Need inputs were excluded from ranking (Supplementary Methods S1), yielding a joint ranking sample of 2,121 tracts. Benchmark comparisons used pairwise complete observations.

### Data Analysis Need Index

The Need Index summarized the 14 indicators using weights derived from principal components analysis (PCA). After median imputation, indicators were oriented so that higher values represented greater need and standardized using statewide means and population standard deviations. For tract i and indicator j, x denotes the imputed value, μ and σ its statewide mean and standard deviation, and s the orientation (−1 for income and +1 otherwise):

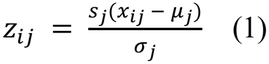

PCA was fitted to standardized indicators, and components with eigenvalues of at least one were retained (Supplementary Methods S2). For each indicator, we summed its absolute loadings across retained components, weighting each loading by the component’s explained-variance proportion, and normalized these sums to nonnegative weights that summed to one (OECD & European Commission, JRC, 2008). In Eq. (2), K denotes the retained components, e their explained-variance proportions, and ℓ the loadings, calculated as eigenvector coefficients multiplied by the square roots of their eigenvalues:

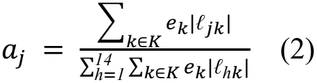

The weighted sum was rescaled to 0–100, with higher scores indicating greater relative need. We used the following min–max operator throughout the analysis, where minima and maxima were calculated over all scored tracts:

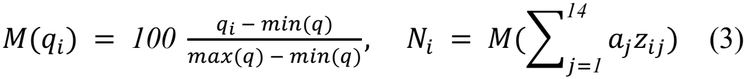

### Resource Index and spatial accessibility

Potential spatial accessibility was measured separately for each resource layer using an enhanced two-step floating catchment area (E2SFCA) approach with Gaussian distance decay, adapting the supply–demand framework of Luo and Qi (2009). The measure considered the supply reachable from each tract and the older-adult population competing for that supply. Demand was defined as the population aged 65 or older in each tract and located at its TIGER internal point. Demand was restricted to older adults, the population of interest, as in Sun et al. (2024). Several layers, including nursing homes, and home health, hospice, and post-acute facilities, also primarily serve older and Medicare populations.

Driving times were calculated on a directed OpenStreetMap road network under free-flow conditions, with a 20-minute catchment; transit-stop accessibility used a 15-minute walking catchment. Network construction and the walking model are described in Supplementary Methods S1.

For travel time t and layer-specific catchment τ, the decay weight was one at zero travel time, declined to zero at the catchment boundary, and was zero beyond the boundary:

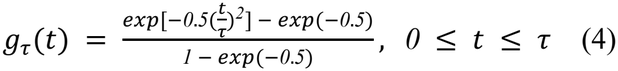

In the first step, supply at each location j was divided by the distance-weighted older-adult population within its catchment. In the second step, each tract i received the sum of reachable supply-to-demand ratios, again weighted by travel time. For resource layer ℓ, S denotes supply, P the older-adult population, and t with subscript ab the travel time from location a to location b:

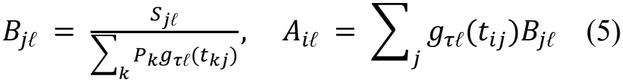

Here B is the supply-to-demand ratio at a resource location, and A is tract accessibility. Supply and competing demand were restricted to New Jersey; further computational details are given in Supplementary Methods S1.

For each of the six access layers, nonnegative accessibility values were capped at the statewide 99th percentile, transformed as log (1 + A), and standardized. PCA weights were then calculated using the same absolute-loading and explained-variance rule as for Need. If u denotes the transformed, standardized access layer and v its normalized PCA weight, the Resource score was:

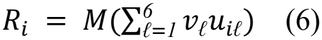

Higher Resource scores indicated greater potential spatial access relative to competing older-adult demand. Layer-specific accessibility measures were retained to examine medical-service access separately from proximity to transit stops.

### Alignment and Priority measures

We used two measures to describe different aspects of the relationship between Need and Resource. Alignment combined a tract’s relative resource availability with concordance between its Need and neighboring Resource to summarize need–resource configuration. The two dimensions jointly defined the measure as a formative composite (Diamantopoulos & Winklhofer, 2001). The first Alignment component was the natural logarithm of the Resource-to-Need score ratio, with one added to each score to ensure the ratio is positive and defined. The second was a local bivariate Moran statistic relating a tract’s Need score to neighboring Resource scores (Anselin, 1995, 2020):

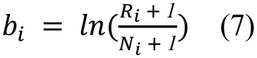

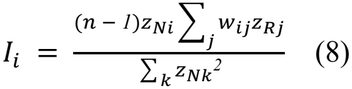

Here n was the number of tracts; zN and zR were statewide standardized Need and Resource scores; and w was a row-standardized Queen-contiguity matrix linking tracts that shared an edge or vertex, with a zero diagonal. Positive values of I indicated that a tract’s Need and its neighbors’ mean Resource departed from their respective statewide means in the same direction, encompassing both high–high and low–low patterns. Both components were converted to percentile scores using average ranks for ties, then averaged with equal weights:

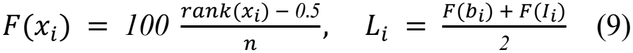

The resulting Alignment score, L, retained the averaged percentile scale; equal weights served as a transparent reference specification (OECD & European Commission, JRC, 2008; Supplementary Methods S2). Higher Alignment indicated higher combined standing on relative resource availability and neighborhood concordance, rather than service sufficiency, and component scores were reported separately. To rank relative need–resource deficits more directly, we calculated Priority, Q, by subtracting Resource from Need and applying the min–max operator:

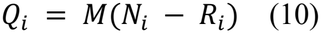

Higher Q indicated greater Need relative to Resource. Because the two indices were scaled separately, Q represented a relative screening score. We also used two geographic definitions of mismatch. Within-tract mismatch comprised jointly eligible tracts with Need at or above its 75th percentile and Resource at or below its 25th percentile. Neighborhood mismatch comprised tracts in significant high-Need/low-neighbor-Resource bivariate Moran quadrants. Spatial clusters of Priority, described below, provided a third geographic perspective.

### Local spatial statistics

Global Moran’s I measured spatial autocorrelation in Need, Resource, Alignment, and Priority. Local Moran statistics identified clusters and outliers, and Getis–Ord Gi* identified hot and cold spots (Getis & Ord, 1992), using row-standardized Queen-contiguity neighborhoods and 999 permutations (Supplementary Methods S1). Local classifications were exploratory and used permutation p ≤ 0.05, without adjustment for multiple testing. Spatial statistics used all 2,181 tracts, whereas cluster counts were restricted to the jointly eligible sample.

### Stability, sensitivity, and benchmark evaluation

We assessed the stability of the fitted scoring procedure by refitting standardization and PCA weights in 10-fold splits, 80% subsamples, and 400 bootstrap replicates (Supplementary Methods S2). Because inputs, imputations, accessibility estimates, and the adjacency graph were held fixed, the resulting intervals describe refitting variability rather than measurement error in source data, geocoding, or travel times.

Weighting sensitivity analyses compared PCA weights with equal weights for Need and Resource and with random-forest weights trained to predict ADI national rank for Need (Supplementary Methods S2). For Alignment, the primary 50/50 combination was compared with 25/75 and 75/25 weightings of resource-to-need balance and spatial concordance.

Travel-time sensitivity was assessed by replacing network-based driving times with a straight-line specification (great-circle distance multiplied by 1.3 at 30 miles per hour), with all other inputs unchanged (Supplementary Methods S1), and comparing score correlations, absolute score differences, and changes in priority rankings.

External comparisons addressed three questions. First, Pearson and Spearman correlations with ADI and SVI assessed convergence with established disadvantage measures, with pairwise sample sizes reported. Second, associations with county Medicare measures, which provided county-level ecological evidence, examined how the indices related to healthcare use and vulnerability. Third, Resource comparisons with HPSA and MUA/P flags assessed correspondence between measured accessibility and recorded administrative shortage designations. Additional checks used a medical-only composite, population-density strata defined by sample-based tertiles, and designation overlap in selected priority groups.

### Spatial regression and multilevel analysis

Regression analyses examined whether spatial dependence in Priority, Q, remained after adjustment for selected tract characteristics. Covariates included the percentage aged 85 or older, PLACES functional limitation and social risk, median household income, the percentage with less than a high school education, transit stop accessibility, and primary care clinician record count. All models used 2,181 tracts. Estimation details are provided in Supplementary Methods S3. We first fitted an ordinary least squares (OLS) model and tested its residuals with Moran’s I, then fitted a maximum-likelihood spatial-lag model:

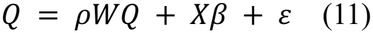

W was the row-standardized Queen matrix, X contained the covariates and intercept, and ρ measured conditional spatial dependence. A county random-intercept model, estimated separately by restricted maximum likelihood, provided a complementary description of between-county clustering:

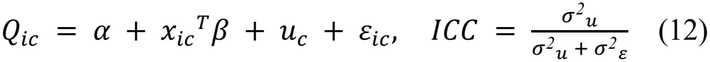

The county random intercept u and tract residual ε were assumed to be independent, normally distributed terms with means of zero and separate variances, and the intraclass correlation coefficient (ICC) described the proportion of conditional variance between counties. Because several covariates also contributed to Need or Resource construction, regression described conditional associations within the composite screening score, and coefficients were interpreted descriptively rather than causally.

## Results

### Sample and index distributions

The study covered 2,181 census tracts with 9,343,809 residents, including 1,605,758 aged 65 or older. Of these tracts, 2,122 met the Need-ranking criteria, and 2,159 met the Resource-ranking criteria. The joint ranking sample of 2,121 tracts (97.2%) contained 98.6% of the statewide older-adult population. Unless otherwise noted, results refer to this joint sample, whereas spatial statistics and regression models used all 2,181 tracts.

The Resource inventory included 1,436 NJ Department of Health licensed-facility locations, 165 HRSA health-center sites, 348 nursing homes, 199 other CMS facility records, 16,796 transit stops, and 2,568 primary-care practice locations (Table S2). The retained Need components explained 58.4% of variation in the 14 standardized indicators, while the single retained Resource component explained 61.3% of variation in the six accessibility layers.

Table 1 and Figure 1 summarize the statistical and geographic distributions of the four measures. Among the 2,159 Resource-eligible tracts, the 20 highest-scoring tracts were in Atlantic (11) and Cumberland (9) counties (Figure 1B). Their median older-adult population was 360.5, compared with 671.0 across the Resource-eligible sample.

**Figure 1.**
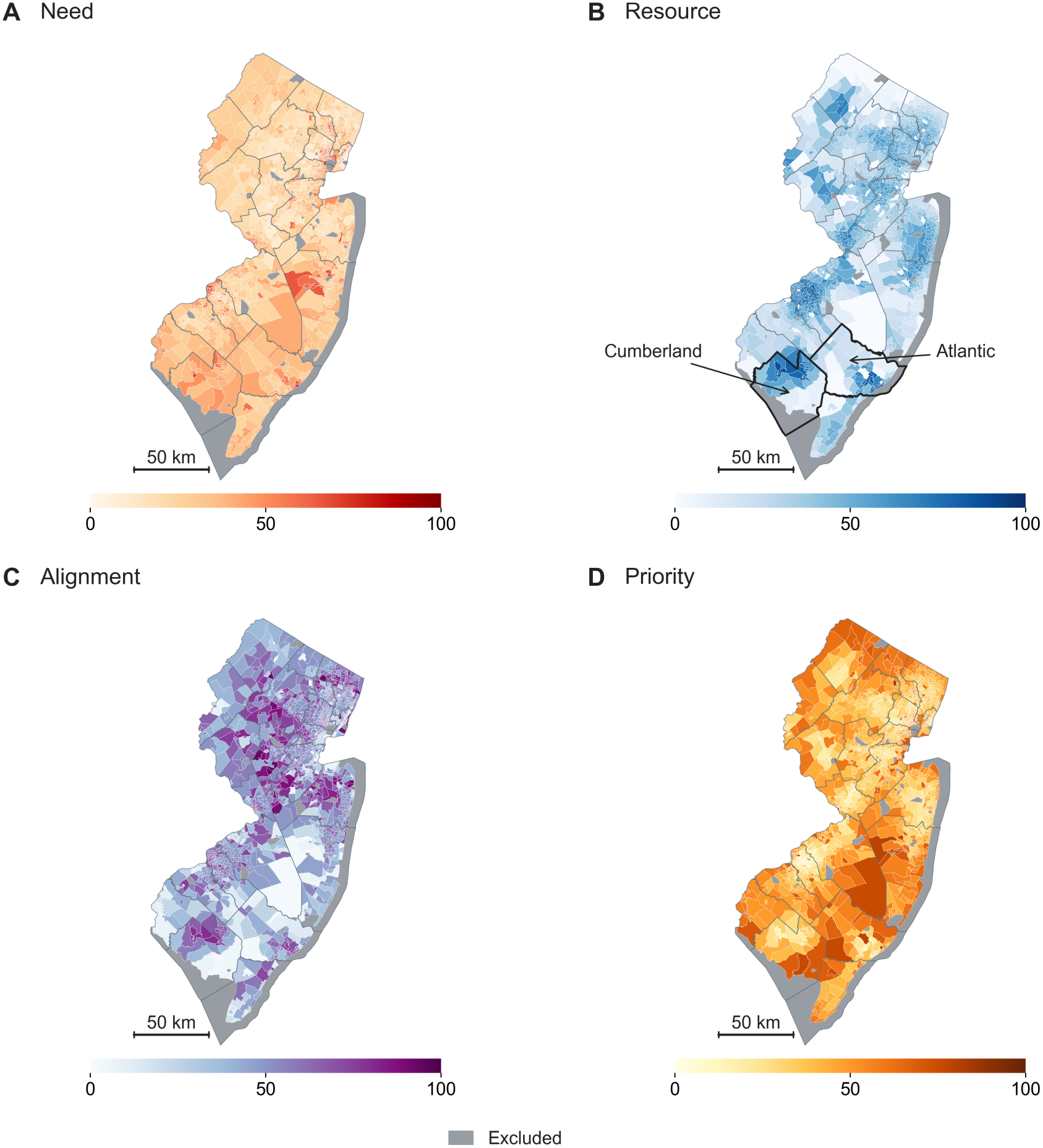
Tract-level distributions of (A) Need, (B) Resource, (C) Alignment, and (D) Priority in New Jersey. Maps show 2,121 jointly rank-eligible tracts; 60 excluded tracts are gray. Scores were calculated for all 2,181 tracts. Higher Need indicates greater measured vulnerability, higher Resource greater potential spatial accessibility, and higher Priority a larger relative need–resource deficit. Higher Alignment indicates higher combined standing on relative resource availability and neighborhood concordance under equal weights. Each 0–100 scale represents a distinct construct. In B, black outlines and arrows locate Atlantic and Cumberland counties, which contain 11 and 9 of the 20 highest-Resource tracts, respectively, among the 2,159 Resource-eligible tracts. Arrowheads locate county interiors, not individual tracts or cities. Thin lines delineate counties. Boundaries: 2025 Census TIGER/Line; NAD83 / New Jersey projection (EPSG:32111).

**Table 1.** Index distributions among the 2,121 jointly eligible census tracts.

| Measure | Mean (SD) | Median (Q1–Q3) | Range |
|---|---|---|---|
| Need | 33.51 (14.45) | 30.87 (23.11–41.62) | 0.00–100.00 |
| Resource | 45.59 (17.93) | 46.90 (35.17–57.43) | 0.00–100.00 |
| Alignment | 50.14 (18.31) | 51.26 (42.41–61.39) | 0.55–96.91 |
| Priority | 39.37 (12.93) | 38.12 (30.56–47.28) | 0.00–93.19 |

Notes: Higher Need indicates greater relative vulnerability; higher Resource indicates greater measured spatial access; higher Priority indicates a larger relative resource deficit. Alignment combines resource-to-need balance with neighborhood concordance. Scaling used all 2,181 scored tracts, so the eligible subset need not attain both scale endpoints.

### Spatial patterns of mismatch

Need and Resource were both spatially clustered across the full tract set, with Moran’s I values of 0.6463 and 0.6784, respectively. Alignment and Priority also showed positive spatial autocorrelation (I = 0.4954 and 0.5671; permutation p = 0.001 for all four measures).

The two mismatch definitions identified overlapping but distinct groups of tracts. Within the jointly eligible sample, high Need combined with low Resource identified 56 tracts (2.6%), containing 64,676 older adults across 17 counties. Ocean County contained 14 of these tracts, and Middlesex contained 7 (Table S4). Need and Resource were positively correlated (Pearson r = 0.3155; Spearman ρ = 0.3316), so fewer tracts met this definition than the approximately 133 expected if the two indices were independent (2,121 × 0.25 × 0.25). The neighborhood definition—high Need with low neighboring Resource—identified 114 tracts (5.4%), of which 30 also met the within-tract definition (Table S5).

Priority clustering showed a further distinction between the number of flagged tracts and their share within a county. Gi* identified 367 hot tracts (17.3% of the joint sample), while local Moran analysis identified 345 high–high tracts (16.3%) at the 0.05 threshold (Figure 2). Ocean and Hudson had the largest numbers of Gi* hot tracts: 54 of 140 eligible tracts (38.6%) and 49 of 178 (27.5%), respectively. In contrast, the largest within-county shares occurred in Salem (16 of 22; 72.7%), Cape May (23 of 32; 71.9%), and Sussex (21 of 41; 51.2%; Table S4).

**Figure 2.**
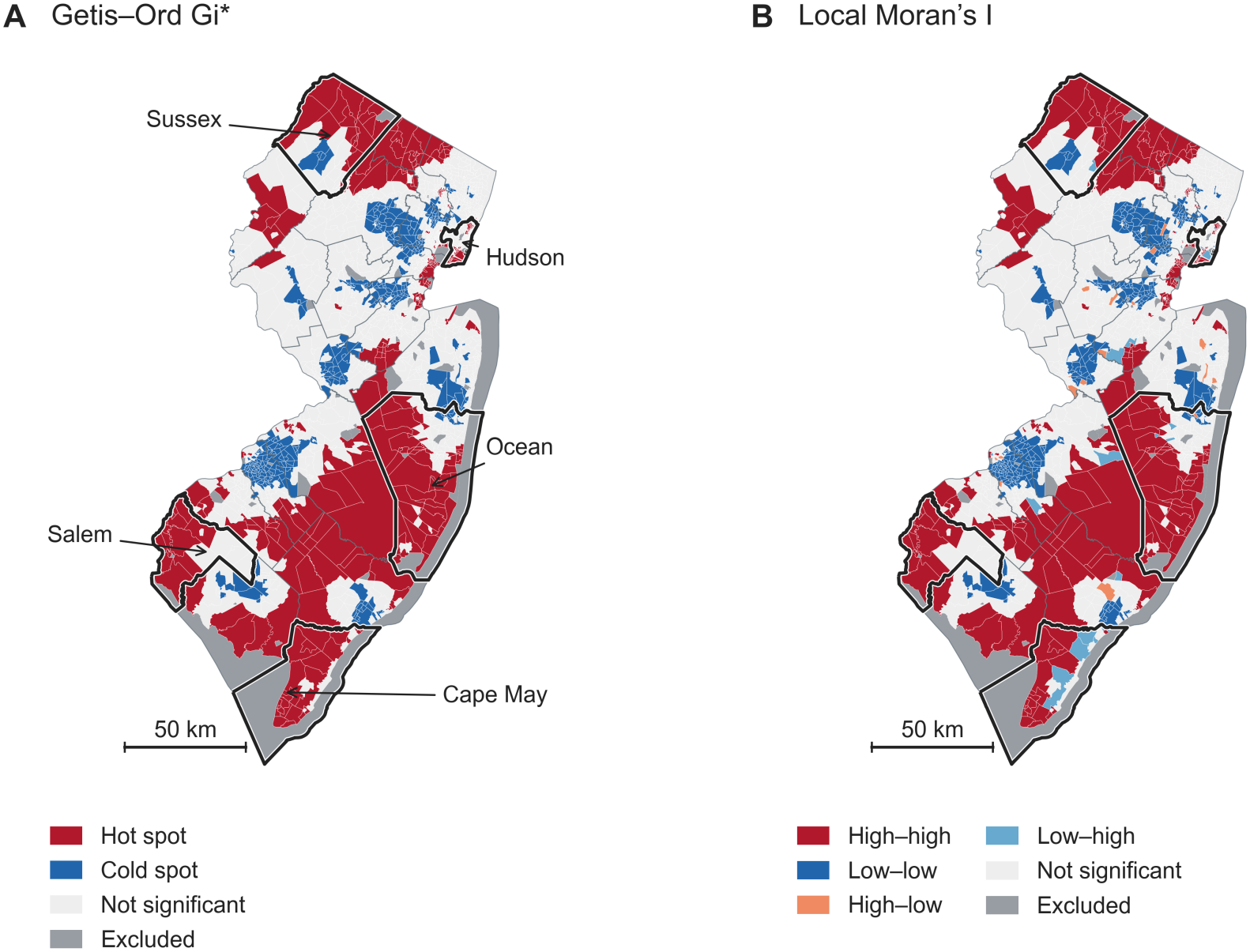
Local spatial patterns of Priority in New Jersey: (A) Getis–Ord Gi* hot and cold spots and (B) local Moran clusters and outliers. Among 2,121 jointly rank-eligible tracts, Gi* identified 367 hot spots and 389 cold spots; local Moran analysis identified 345 high–high and 371 low–low clusters, with 18 high–low and 22 low–high outliers. In local Moran labels, the first term refers to the focal tract and the second to its neighbors. Exploratory classifications use unadjusted permutation p ≤ 0.05; light gray indicates p > 0.05, and darker gray denotes the 60 excluded tracts. Statistics used all 2,181 tracts, Queen contiguity, and 999 permutations; exclusion affected display only. Thick black outlines in both panels delineate Sussex, Hudson, Ocean, Salem, and Cape May counties; arrows in A identify these counties. Thin lines delineate other counties. Boundaries: 2025 Census TIGER/Line; NAD83 / New Jersey projection (EPSG:32111).

### Stability and sensitivity to weighting and travel assumptions

Need, Resource, and Alignment changed little when the scoring procedure was refitted, with inputs and spatial specifications held fixed. Mean Spearman correlations with full-data scores were at least 0.9999, and median tract-level 95% bootstrap score intervals were 1.1–1.5 points wide (Table 2).

**Table 2.**
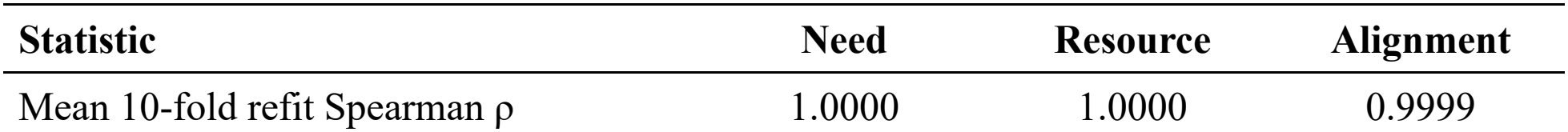
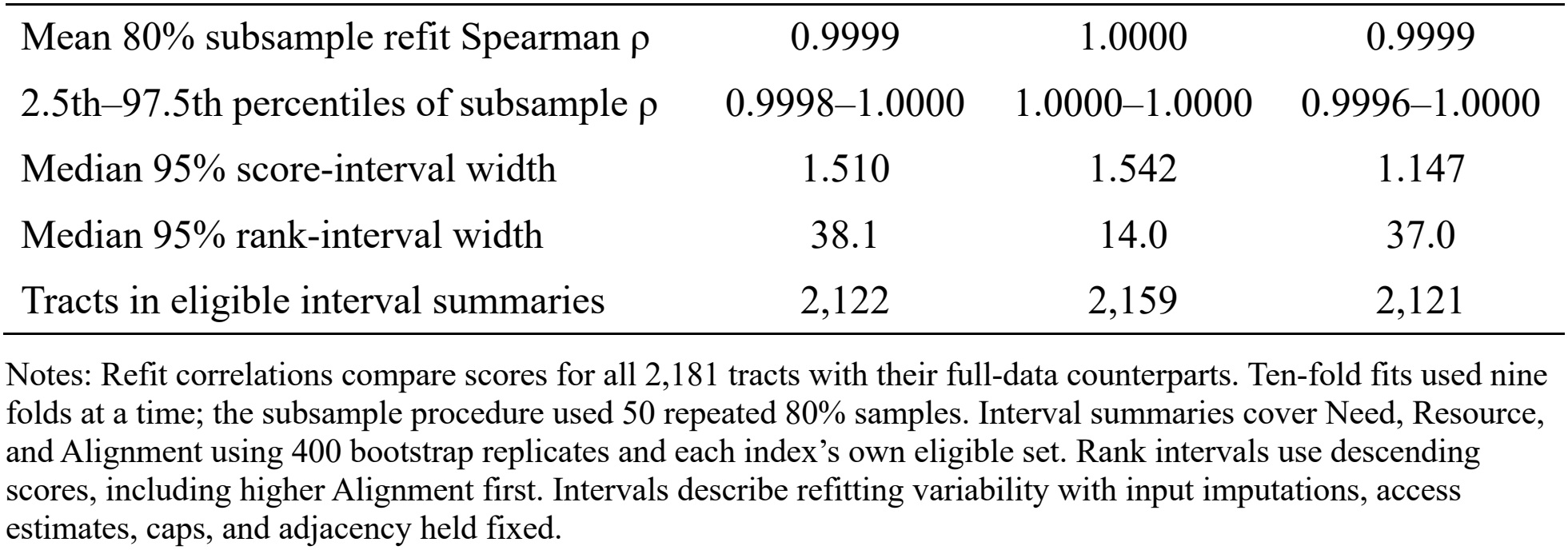
Conditional score and rank stability under refitting and bootstrap resampling.

| **Statistic** | **Need** | **Resource** | **Alignment** |
|---|---|---|---|
| Mean 10-fold refit Spearman ρ | 1.0000 | 1.0000 | 0.9999 |
| Mean 80% subsample refit Spearman ρ | 0.9999 | 1.0000 | 0.9999 |
| 2.5th–97.5th percentiles of subsample ρ | 0.9998–1.0000 | 1.0000–1.0000 | 0.9996–1.0000 |
| Median 95% score-interval width | 1.510 | 1.542 | 1.147 |
| Median 95% rank-interval width | 38.1 | 14.0 | 37.0 |
| Tracts in eligible interval summaries | 2,122 | 2,159 | 2,121 |

Notes: Refit correlations compare scores for all 2,181 tracts with their full-data counterparts. Ten-fold fits used nine folds at a time; the subsample procedure used 50 repeated 80% samples. Interval summaries cover Need, Resource, and Alignment using 400 bootstrap replicates and each index’s own eligible set. Rank intervals use descending scores, including higher Alignment first. Intervals describe refitting variability with input imputations, access estimates, caps, and adjacency held fixed.

Need and Resource rankings varied little across weighting schemes, while Alignment rankings were more responsive to the balance between its two dimensions. Need ranks correlated closely under PCA and equal weighting (Spearman ρ = 0.9878) and under PCA and the ADI-trained random-forest weights (ρ = 0.9721). Resource ranks were also similar under PCA and equal weighting (ρ = 0.9952). The two Alignment components were weakly negatively correlated (ρ = −0.1791). Compared with the primary 50/50 combination, Alignment rank correlations were 0.8258 when resource-to-need balance received a 25% weight and spatial concordance a 75%, and 0.7781 under the reverse allocation.

Resource rankings were more sensitive to travel measurement than to PCA versus equal weighting. Across all 2,181 tracts, network-based and straight-line Resource scores had Pearson r = 0.7873 and Spearman ρ = 0.8013, with a mean absolute difference of 9.41 points (Figure 3). The specifications shared 60 of the 100 highest-Resource tracts. Changes also extended to Alignment and Priority, whose rank correlations between specifications were 0.7974 and 0.8363, respectively. The two specifications shared 60 of the 100 highest-Priority tracts.

**Figure 3.**
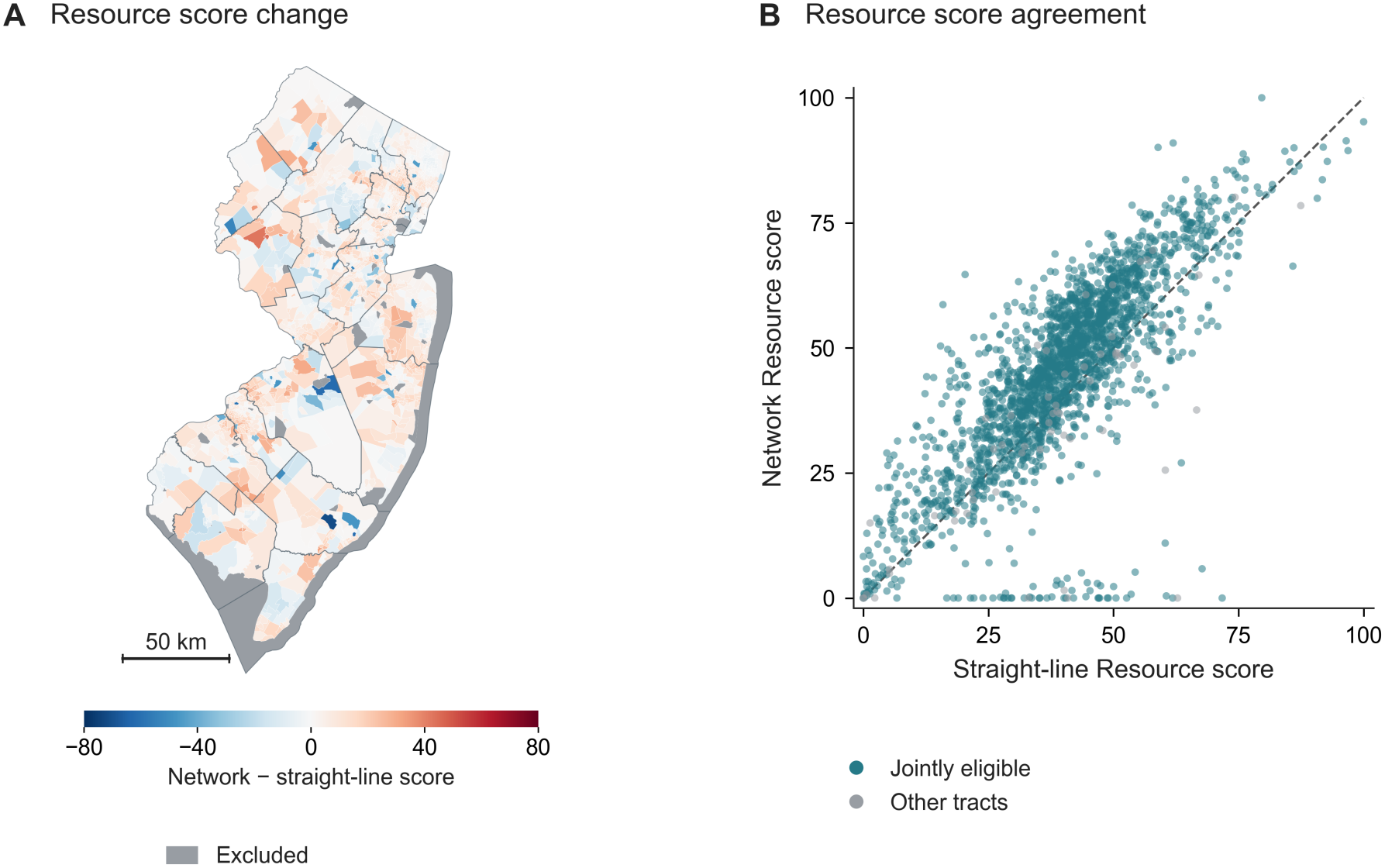
Sensitivity to the Resource travel-time specification. (A) Network-based minus straight-line Resource scores for 2,121 jointly rank-eligible tracts; the remaining 60 tracts are gray. Positive values indicate higher network-based scores. (B) Resource scores for all 2,181 tracts; teal denotes joint eligibility, gray denotes other tracts, and the dashed line indicates equal scores. Spearman correlation is 0.8013, and the mean absolute score difference is 9.41 points. The specifications share 60 of the 100 highest-Priority tracts. The straight-line model adjusts distance for circuity and driving speed, while the network model uses free-flow road-network times. The walking layer and other inputs were held fixed. Score differences incorporate the travel specification and separate min–max scaling. Thin lines delineate counties. Boundaries: 2025 Census TIGER/Line; NAD83 / New Jersey projection (EPSG:32111).

### Associations with external benchmarks

Need was more closely related to established measures of disadvantage than to the older-adult population share alone. It was positively associated with tract ADI national rank (Pearson r = 0.6863; Spearman ρ = 0.7220; n = 2,155) and overall SVI (r = 0.7921; ρ = 0.8173; n = 2,165), as well as the SVI poverty and disability measures. Its association with the SVI percentage aged 65 or older was close to zero (r = 0.0543; ρ = −0.0740; n = 2,170) (Table 3), distinguishing the observed Need rankings from older-adult population concentration.

**Table 3.** Tract and county associations with external benchmark measures.

| **Index** | **Benchmark** | **n** | **Pearson r** | **Spearman ρ** |
|---|---|---|---|---|
| **Tract comparisons** |  |  |  |  |
| Need | ADI national rank | 2,155 | 0.6863 | 0.7220 |
| Need | SVI overall rank | 2,165 | 0.7921 | 0.8173 |
| Need | SVI age ≥65 (%) | 2,170 | 0.0543 | -0.0740 |
| Need | SVI disability (%) | 2,166 | 0.5474 | 0.5431 |
| Need | SVI poverty (%) | 2,166 | 0.8403 | 0.8297 |
| Resource | ADI national rank | 2,155 | 0.3200 | 0.3264 |
| Alignment | ADI national rank | 2,155 | -0.1968 | -0.2060 |
| Priority | ADI national rank | 2,155 | 0.2223 | 0.2373 |
| **County comparisons** |  |  |  |  |
| Need | Emergency-department visits | 21 | 0.6772 | 0.5922 |
| Priority | Emergency-department visits | 21 | 0.0394 | 0.0610 |
| Need | Acute-hospital readmissions | 21 | 0.4936 | 0.4429 |
| Priority | Acute-hospital readmissions | 21 | -0.0869 | -0.0896 |
| Need | Dual eligibility | 21 | 0.5472 | 0.5117 |
| Priority | Dual eligibility | 21 | -0.2661 | -0.3649 |
| Need | Home-health visits | 21 | 0.5940 | 0.4974 |
| Priority | Home-health visits | 21 | -0.0085 | 0.0883 |
| Need | FQHC/rural-health-clinic visits | 21 | 0.6377 | 0.5494 |
| Priority | FQHC/rural-health-clinic visits | 21 | 0.0131 | 0.1506 |

Notes: Tract sample sizes reflect pairwise availability, rather than joint ranking eligibility. County indices are weighted by population aged ≥65; Medicare benchmarks use the 2024 all-age Original Medicare records. Visit measures are per 1,000 beneficiaries; readmissions and dual eligibility are percentages. Correlations describe area-level associations without spatial adjustment. ADI/SVI comparisons assess convergence with constructs represented in Need.

County Medicare comparisons distinguished Need from Priority. Across the 21 counties, older-adult-population-weighted Need was positively associated with emergency-department visits (r = 0.6772; ρ = 0.5922), acute-hospital readmissions (r = 0.4936; ρ = 0.4429), and dual eligibility (r = 0.5472; ρ = 0.5117). Priority showed correlations close to zero with emergency-department visits (r = 0.0394; ρ = 0.0610) and readmissions (r = −0.0869; ρ = −0.0896).

Resource had weak positive correlations with recorded HPSA and MUA/P tract-component flags (r = 0.1314 and 0.1862, respectively; n = 2,159). Restricting the composite to the five equally weighted medical layers yielded correlations of 0.1029 and 0.1578. HPSA correlations also differed across population-density tertiles, from −0.0513 and −0.0503 in the two lower tertiles to 0.2894 in the highest.

The geographic screens and recorded shortage flags identified largely different groups of tracts. Among the 56 high-Need/low-Resource tracts, 2 (3.6%) had an HPSA flag, and 9 (16.1%) had an MUA/P flag. Among the 100 highest-Priority tracts, the corresponding counts were 3 and 18.

### Residual spatial dependence and county variation

Spatial dependence in Priority remained after adjustment for the selected tract characteristics. The OLS model accounted for 26.8% of score variation (R² = 0.2683; adjusted R² = 0.2659), but its residuals were spatially autocorrelated (Moran’s I = 0.5771; p < 0.001). The spatial-lag model estimated ρ = 0.6994 (95% CI 0.6656–0.7333; p < 0.001), with an in-sample pseudo-R² of 0.6221 (Table 4). The spatial-lag structural residuals showed little remaining autocorrelation (Moran’s I = 0.0181; p = 0.092).

**Table 4.** Priority regression coefficients and model diagnostics.

| **Covariate** | **OLS coefficient** | **OLS p** | **Spatial-lag coefficient (95% CI)** |
|---|---|---|---|
| Intercept | 39.6272 | <0.001 | 11.7256<br>(10.364, 13.087) |
| Age ≥85 (%) | 1.2456 | <0.001 | 1.8438<br>(1.434, 2.254) |
| Functional limitation | 9.6187 | <0.001 | 4.4485<br>(3.372, 5.525) |
| Social risk | -5.4183 | <0.001 | -1.6510<br>(-2.682, -0.620) |
| Median household income | -0.3866 | 0.3148 | -0.1902<br>(-0.736, 0.355) |
| Less than high school (%) | 1.2385 | 0.0027 | 0.7717<br>(0.188, 1.355) |
| Transit-stop accessibility | -1.5295 | <0.001 | -1.2352<br>(-1.605, -0.865) |
| Primary-care clinician record count | -0.9519 | <0.001 | -0.4897<br>(-0.833, -0.146) |
| **Model diagnostics** |  |  |  |
| **Model** | **Measure** |  | **Estimate** |
| OLS | R<sup>2</sup> |  | 0.2683 |
| OLS | Adjusted R<sup>2</sup> |  | 0.2659 |
| OLS | Residual Moran’s I |  | 0.5771 |
| Spatial lag | Pseudo-R<sup>2</sup> |  | 0.6221 |
| Spatial lag | Spatial coefficient ρ |  | 0.6994 |
| County random intercept | Between-county variance |  | 30.0640 |
| County random intercept | Residual variance |  | 105.7976 |
| County random intercept | ICC |  | 0.2213 |

Notes: All models use 2,181 tracts; the random-intercept model has 21 counties. Predictors were standardized, while Priority remained on its score scale. Spatial-lag entries are structural coefficients with asymptotic Wald 95% confidence intervals, not direct or indirect impact estimates. The p-value column refers to OLS; values below 0.001 are displayed as <0.001. The spatial-lag model converged, and county-model variance estimates were substantively equivalent across the converged BFGS and Powell refits.

The county random-intercept model yielded an ICC of 0.2213 (Table 4): approximately 22.1% of the conditional variance in Priority lay between counties after adjustment for the seven tract-level covariates.

Functional limitation had the largest positive OLS coefficient among the standardized covariates: 9.6187 Priority points per predictor SD, compared with a spatial-lag coefficient of 4.4485. The percentage aged 85 or older and lower educational attainment also had positive coefficients in both models, whereas transit-stop accessibility and primary-care clinician record count had negative coefficients. Social risk had a negative conditional coefficient despite its positive orientation in Need.

## Discussion

This study developed a tract-level framework for identifying where neighborhood need and older adults’ potential access to services diverge. Wang and Luo (2005) distinguished spatial access from nonspatial barriers when identifying underserved areas; our framework extends this distinction across multiple resource types and spatial perspectives. In New Jersey, Need tracked social vulnerability rather than the share of older residents. Need and Resource were positively correlated, so within-tract mismatch was less common than expected under independence. The three screens identified overlapping but distinct sets of tracts, and most high-Need/low-Resource tracts lacked shortage designations. Priority clustering persisted after covariate adjustment, and most of its conditional variance lay within counties.

### Locating mismatch from more than one spatial perspective

The framework’s main contribution is to treat the spatial definition of mismatch as information rather than as a nuisance. Place effects depend on how contexts are conceptualized and bounded (Macintyre et al., 2002; Cummins et al., 2007), and results can change with the areal unit or neighborhood definition (Fotheringham & Wong, 1991; Kwan, 2012). Our three screens ask different spatial questions: whether vulnerability in a tract exceeds the services reachable from it, whether a vulnerable tract is surrounded by tracts with low access, and where relative deficits form contiguous areas.

Of the 56 within-tract and 114 neighborhood mismatch tracts, only 30 met both definitions. These tracts show deficits both within the tracts and in their surroundings and may warrant earlier local assessment. Tracts identified by only one definition point to a narrower problem: a local gap in a tract whose neighbors may be better served, or a surrounding shortfall that the tract’s own score does not reveal.

County summaries added a further distinction. Ocean County had the most Priority hot tracts (54 of 140 eligible tracts), whereas in Salem, Cape May, and Sussex more than half of eligible tracts were hot spots (Figure 2). A cluster within a large county calls for targeted local outreach; a deficit spanning most of a small county calls for county-wide service development.

Priority, which ranks relative deficits, is the framework’s screening measure, whereas Alignment describes need–resource configuration. Alignment’s two components were weakly negatively correlated (ρ = −0.18), so similar scores can arise from different situations. High–high and low–low concordance, for example, both raise Alignment but involve different levels of Need. Alignment should therefore be read with its components and spatial categories, not as a ranking of underservice.

### Where need and potential access diverge

Need converged with the SVI and ADI, partly because the indices share ACS inputs such as poverty, education, and disability (Lou et al., 2023). Need was nearly unrelated to the share of the older-adult population, indicating that neighborhood vulnerability and older-adult concentration are largely distinct dimensions in New Jersey. Older-adult concentration still enters the framework through the demand side of Resource. Under the E2SFCA method, larger older populations compete for the same reachable services, resulting in lower accessibility (Luo & Qi, 2009). Priority therefore reflects both neighborhood vulnerability and the size of the older population that available services must serve.

Because Need and Resource were positively correlated (r = 0.32), high-need tracts tended to have higher rather than lower measured access. High-need tracts in New Jersey are often urban, where facilities, clinicians, and transit stops are concentrated. At the level of geographic opportunity, this pattern runs counter to the inverse care law (Hart, 1971). Two features of the measurement qualify this conclusion. Restricting demand to older adults omits competition from younger residents, so the urban advantage may be smaller than measured. Availability was also counted as service locations rather than capacity, so the pattern reflects the opportunity to access services, not the adequacy of care. Even so, it cautions against using disadvantage indices alone as proxies for underservice.

Mismatch nonetheless took several geographic forms. Within-tract mismatch arose less often in the most disadvantaged cities than in places where high need coincided with dispersed availability and large older populations. Ocean County contained 14 of the 56 within-tract mismatch tracts, and Middlesex contained 7. Seven of the 30 tracts meeting both definitions, in Ocean, Middlesex, and Morris counties, had more than 2,000 residents aged 65 or older (Table S5), about three times the median for Resource-eligible tracts. In such tracts, older-adult concentration raises Need through its age-related indicators and lowers Resource through the demand denominator. On-site clinics, shuttles, and similar services are not captured in the source data, so local review should confirm whether these deficits reflect actual gaps.

Priority clusters were not confined to suburban and rural settings. Despite its density, Hudson had 49 Priority hot tracts (27.5% of its eligible tracts). Its mean Resource (41.1) was below the state mean (45.6), whereas its mean Need (34.9) was close to the state mean (33.5; Table S4). Hudson borders Manhattan, so the exclusion of out-of-state providers may contribute to its lower measured access. Conversely, the 20 highest-Resource tracts, all in Atlantic and Cumberland counties, had a median of 360.5 older residents, compared with 671.0 across Resource-eligible tracts. High Resource can therefore reflect low competing demand as well as abundant supply, a property shared by other demand-relative measures of older adults’ access (Sun et al., 2024).

### Comparison with healthcare shortage designations

Resource had weak positive correlations with recorded HPSA and MUA/P flags (r = 0.13 and 0.19), including when the composite was restricted to medical services. For HPSA, the association appeared only in the highest population-density tertile (r = 0.29), so the relationship varied with population density as well as with the measure compared. The two approaches also selected largely different places: of the 56 high-Need/low-Resource tracts, 2 had an HPSA flag and 9 an MUA/P flag. Designations identify populations eligible for federal programs under fixed scoring rules, whereas Resource estimates continuous potential access to several service types. Continuous, multiservice measures could therefore complement designation reviews. They could identify candidate areas between designation cycles and cover services, such as home health and long-term care, that primary-care designations do not address (Wang & Luo, 2005).

### What Priority does and does not measure

At the county level, Need was positively associated with emergency department visits, readmissions, and dual eligibility, whereas Priority showed near-zero correlations with emergency department visits and readmissions. Priority is therefore not a proxy for disadvantage: because high-need urban tracts often have high measured access, their relative deficits are smaller. This absence of association neither supports nor refutes Priority as a measure of unmet need. The comparison involved only 21 counties and used all-age Original Medicare records, which exclude Medicare Advantage enrollees. Utilization also reflects both need and access, and access depends on affordability, acceptability, and service organization as well as geography (Penchansky & Thomas, 1981; Levesque et al., 2013). Priority should therefore be read as a screen for deficits in potential spatial access. Its criterion validity should be tested against access-sensitive outcomes, such as potentially preventable hospitalizations, at finer geographic scales.

### Robustness to specification, boundaries, and spatial structure

Stable scores did not guarantee stable place selection. Scores changed little under refitting, and Need and Resource rankings were nearly unchanged under alternative weights (ρ ≥ 0.97). The network and straight-line travel models, however, shared only 60 of the 100 highest-Priority tracts (Figure 3). Consistent with Saisana et al. (2005), composite indices should be judged by whether the same places remain priorities, not only by whether scores remain correlated. Planners can give most weight to tracts that remain high priority across specifications and treat the rest as candidates for confirmation.

Boundary effects also require caution. Salem, Cape May, and Sussex, the counties with the highest shares of hot tracts, lie along the state border or the coast. Residents there may use out-of-state services, and edge tracts have fewer neighbors for local statistics. Because supply and competing demand were restricted to New Jersey, accessibility near state borders, including near New York City and Philadelphia, is less certain (Gao et al., 2017), and border clusters warrant particular local confirmation.

Spatial clustering of Priority is also partly built into the measurement, because overlapping catchments link nearby tracts through shared facilities and competing populations. The spatial-lag model accounted for most of the residual autocorrelation, and only 22.1% of conditional variance lay between counties. Both results support tract-level rather than county-level assessment. Because several covariates also contributed to Need or Resource, regression coefficients, including the negative coefficient for social risk, describe conditional associations rather than marginal effects.

### Implications for planning and practice

The framework supports a sequence for local service review. Planners can begin with tracts that meet both mismatch definitions and remain high priority across travel specifications, then examine the resource layers driving each tract’s profile. Community nurses, Area Agencies on Aging, health centers, and transportation providers can then work with older residents and caregivers to determine whether a measured deficit reflects appointment constraints, travel barriers, or a mismatch between available services and care needs. Each calls for a different response. Tract-level profiles could also inform the needs assessments that underpin area plans prepared by Area Agencies on Aging under the Older Americans Act. The framework relies largely on national public data, and its state-specific inputs have equivalents in other states’ licensing records and GTFS feeds, so it is transferable to other states.

### Limitations and future research

Several measurement choices shape interpretation. Most Need indicators describe the general population or all adults rather than older residents. The PLACES measures are model-based estimates partly derived from ACS covariates, which may strengthen their agreement with ACS-based indices. ACS margins of error were not carried into the scores, so the refitting analyses describe variability in the scoring procedure, not uncertainty in the source data.

The Resource Index measured locations and records rather than capacity, staffing, appointment availability, or quality. Facilities listed in more than one source contributed to more than one layer. Home-health and hospice agencies were represented by office locations, although their care is delivered in patients’ homes. Transit stops were counted regardless of service frequency, and paratransit was not included. Residences were represented by tract internal points, and free-flow driving times assume access to a car, which overstates access for older adults who do not drive. Results may also depend on the tract as the unit of analysis and on Queen contiguity as the neighborhood definition (Fotheringham & Wong, 1991; Kwan, 2012). Local cluster classifications were not adjusted for multiple testing. Among the 2,121 jointly eligible tracts, about 106 would be expected to reach p ≤ 0.05 by chance alone.

This cross-sectional, ecological analysis cannot establish individual unmet need or the effects of resource allocation. Its county Medicare benchmarks were limited to 21 counties, and benchmark source years differed from those of the service inventory. Future work should first include providers and populations across state boundaries, service capacity, and all-age demand. Second, it should model door-to-door multimodal travel, including paratransit, and carry source-data uncertainty into the scores. Third, it should evaluate Priority against age-specific, access-sensitive outcomes and apply the framework in other states and over time. Collaboration with older residents, community nurses, and local service organizations would connect measured deficits to the barriers residents report.

## Conclusion

Neighborhood needs and older adults’ potential access to services do not align homogeneously in New Jersey, and the extent to which they diverge depends on how mismatch is defined spatially. A framework that measures need and multiservice access on the same tract units, and reads their relationship within tracts, across neighboring tracts, and through spatial clustering, identified places that county summaries and federal shortage designations largely missed. Most conditional variation in relative deficits lay within counties, and most high-need, low-resource tracts lacked shortage designations. County-level data and designation status alone are therefore insufficient guides to where older adults face gaps. Built from publicly available data, the framework is transferable to other settings. State and county aging-services agencies could use it to decide where, and for which services, local assessment should begin, and shortage-designation reviews could draw on it to identify candidate areas between designation cycles.

## Data Availability

The data sources used in this study are described in the Methods section and Supplementary Material. The 2023 New Jersey Area Deprivation Index data used for external validation were obtained from the University of Wisconsin Neighborhood Atlas after registration and acceptance of its terms of use. The manuscript and Supplementary Material report the results of the census tract and county analyses.

