## Supplementary Tables for "Where Need and Access Diverge: A Spatial Screening Framework for Locating Older Adults’ Service Gaps Across New Jersey Census Tracts"

### Supplementary Material

### Contents


Supplementary Methods S1. Data linkage, ranking eligibility, and travel-time estimation
Supplementary Methods S2. Index weighting and stability procedures
Supplementary Methods S3. Regression estimation details
Supplementary Methods S4. Software and reproducibility
Table S1. Need Index indicators, data sources, distributions, and weights
Table S2. Resource Index input layers, availability units, travel specifications, and weights
Table S3. Contextual aging-service listings identified by natural-language and rule-based extraction
Table S4. County summary of index scores, mismatch tracts, and Priority clusters
Table S5. Census tracts meeting both the within-tract and neighborhood mismatch definitions


### Supplementary Methods S1. Data linkage, ranking eligibility, and travel-time estimation

All tract-level inputs were linked to the 2,181 New Jersey census tracts (2020 boundaries, 2025 TIGER/Line release) by 11-digit Census geographic identifiers (GEOIDs), with checks for duplicate identifiers and source coverage. Inputs were drawn from source-specific observation periods and release dates (Tables S1 and S2). For benchmark comparisons, valid block-group national percentile ranks from the 2023 Area Deprivation Index were averaged within tracts without population weighting, and the 2022 CDC/ATSDR Social Vulnerability Index was linked directly by tract GEOID.

**Missing data and ranking eligibility.** Missing Need inputs were replaced with statewide medians, and imputation flags were retained. All 2,181 tracts received scores and remained in the spatial neighborhood graph. To avoid ranking based on small denominators or imputed values, Need ranking required a total population of at least 100 and no imputation among the 14 inputs. Resource ranking required a total population of at least 100, positive land area, and at least 30 residents aged ≥65 years. Alignment and Priority ranking required eligibility for both indices, yielding a joint ranking sample of 2,121 tracts.

Driving times were calculated on a directed road graph built from the Geofabrik OpenStreetMap extract for New Jersey (3,774,670 nodes and 7,425,895 directed edges) using Dijkstra’s shortest-path algorithm, with searches limited to 22 minutes. Segment travel time equaled segment length divided by the posted speed limit (OpenStreetMap maxspeed tag) or, where no limit was recorded, a default speed for the road class. Tract internal points and resource locations were snapped to the nearest network node, and the straight-line connector distance was charged at 30 miles per hour. Travel times represented free-flow conditions and did not account for congestion. Both steps of the enhanced two-step floating catchment area (E2SFCA) calculation used the same residence-to-resource travel-time matrix, preserving travel direction on the network. Resource locations with no positive weighted demand were assigned a supply-to-demand ratio of zero.

Transit-stop accessibility used a straight-line walking model (great-circle distance multiplied by a circuity factor of 1.3, at 3 miles per hour, with a 15-minute catchment) because pedestrian paths are not represented in the directed driving graph. In the travel-time sensitivity analysis, the alternative driving specification estimated travel time from great-circle distance multiplied by 1.3 at 30 miles per hour; input layers, demand population, distance decay, index-construction procedures, and the walking model were otherwise unchanged.

The Queen-contiguity graph used for local spatial statistics and the bivariate Moran component of Alignment contained no isolated tracts, so no neighbor attachment was required. Local Moran and Getis–Ord Gi* statistics used row-standardized Queen-contiguity weights and 999 permutations, with the focal tract included in its own neighborhood for Gi*.

### Supplementary Methods S2. Index weighting and stability procedures

**PCA weighting.** For both indices, principal components with eigenvalues of at least one were retained; if no component had met this criterion, the first component would have been retained. Two components were retained for Need and one for Resource (Tables S1 and S2).

**Random-forest weighting.** For the weighting sensitivity analysis, a 500-tree random forest was trained to predict tract-mean ADI national rank from the 14 Need indicators using an 80/20 training–test split (1,724 and 431 tracts; held-out $R^2 = 0.676$). Permutation importance was computed on the held-out subset over 20 repeats and normalized to nonnegative weights (Table S1). Because ADI also served as a validation benchmark, this version was used only to assess sensitivity to weighting.

**Alignment weights.** The primary Alignment specification averaged the percentile scores of its two components with equal weights. Under this rule, a one-point increase in either component’s percentile score offset a one-point decrease in the other, giving the two dimensions symmetric nominal weights as a reference specification (OECD & European Commission, JRC, 2008). Component scores and spatial categories were reported separately to distinguish the configurations underlying a similar total score. Sensitivity analyses compared the primary 50/50 combination with 25/75 and 75/25 allocations for resource-to-need balance and spatial concordance, respectively.

**Refit stability.** Shuffled 10-fold splits were fitted on nine folds at a time, and a second procedure used 50 random subsamples containing 80% of tracts. After each refit, the standardization parameters and PCA weights estimated on the subset were applied to all 2,181 tracts, and the resulting scores were compared with full-data scores using Spearman correlations.

**Bootstrap intervals.** We used 400 bootstrap replicates to describe score and rank stability under refitting for Need, Resource, and Alignment. Tracts were sampled with replacement for refitting, the fitted weights were applied to all tracts, and Alignment was recalculated from the refitted Need and Resource scores. Original imputations, accessibility caps, travel-access estimates, and the adjacency graph were held fixed; local permutation p values were not recalculated. The 2.5th and 97.5th percentiles defined the reported intervals. Ranks were ordered from highest to lowest score within each index’s eligible sample, including higher Alignment first. The intervals summarized refitting variability conditional on these fixed inputs and excluded source-data measurement error, geocoding error, and uncertainty in road travel times.

### Supplementary Methods S3. Regression estimation details

Missing clinician counts were set to zero; other missing covariates were median-imputed before predictor standardization. All models used the 2,181 tracts. Asymptotic Wald intervals summarized uncertainty in the spatial-lag coefficients. An exploratory Moran test of the spatial-lag structural residuals used 999 permutations with model parameters held at their fitted values.

The county random-intercept model was estimated separately by restricted maximum likelihood. Numerical stability was assessed by refitting the model with the BFGS and Powell optimizers and examining the final random-effects covariance and observed information matrices. Variance estimates were substantively equivalent across the converged refits; estimates from the BFGS refit are reported.

### Supplementary Methods S4. Software and reproducibility

Data preparation and analysis used Python with pandas 2.3.3, NumPy 2.2.6, SciPy 1.15.3, scikit-learn 1.7.2, GeoPandas 1.1.3, Shapely 2.1.2, NetworkX 3.4.2, libpysal 4.13.0, esda 2.7.0, spreg 1.9.0, statsmodels 0.14.6, and spaCy 3.8.14.

Processing scripts, dependency specifications, data-source manifests with file checksums, intermediate quality checks, and analysis outputs documented the analysis sequence. Random seeds were set to 42 for stochastic procedures. All analyses used public aggregate population and health data and public provider-location records; no individual patient records were analyzed.

**Table S1.** Need Index indicators, data sources, distributions, and weights

| Indicator | Source | Denominator (universe) | Direction | Mean (SD) | Missing, n | PCA weight | RF weight |
| --- | --- | --- | --- | --- | --- | --- | --- |
| *Demographic* | | | | | | | |
| Aged 65 or older (%) | ACS B01001 | Total population | + | 17.78 (9.82) | 9 | 0.049 | 0.015 |
| Aged 85 or older (%) | ACS B01001 | Total population | + | 2.13 (2.39) | 9 | 0.039 | 0.011 |
| *Economic* | | | | | | | |
| Below the poverty level (%) | ACS B17001 | Population for whom poverty status is determined | + | 10.33 (10.04) | 13 | 0.086 | 0.006 |
| Median household income (US$) | ACS B19013 | Households | − (reversed) | 112,053 (50,086) | 31 | 0.088 | 0.459 |
| Less than high-school education (%) | ACS B15003 | Population aged ≥25 years | + | 9.78 (9.39) | 9 | 0.094 | 0.002 |
| *Health and disability* | | | | | | | |
| With a disability (%) | ACS B18101 | Civilian noninstitutionalized population | + | 11.29 (6.07) | 13 | 0.070 | 0.080 |
| Without health insurance (%) | ACS B27001 | Civilian noninstitutionalized population | + | 7.58 (8.32) | 13 | 0.085 | 0.003 |
| Chronic disease burden (composite) | CDC PLACES: diabetes, high blood pressure, coronary heart disease, stroke, COPD | Adults aged ≥18 years | + | 11.46 (2.45) | 12 | 0.091 | 0.032 |

| Indicator | Source | Denominator (universe) | Direction | Mean (SD) | Missing, n | PCA weight | RF weight |
| --- | --- | --- | --- | --- | --- | --- | --- |
| Functional limitation (composite) | CDC PLACES: cognitive, mobility, self-care, independent-living, and any disability | Adults aged ≥18 years | + | 12.01 (3.68) | 12 | 0.097 | 0.316 |
| *Social, access, and housing* | | | | | | | |
| No Internet subscription (%) | ACS B28002 | Households | + | 5.61 (6.45) | 15 | 0.064 | 0.004 |
| Older-adult households living alone (%) | ACS B11007 | Households with ≥1 person aged ≥65 years | + | 35.04 (16.68) | 20 | 0.047 | 0.006 |
| Renter housing-cost burden ≥30% (%) | ACS B25070 | Renter-occupied units with computed gross rent as a share of income | + | 51.47 (19.26) | 36 | 0.035 | 0.001 |
| Owner housing-cost burden ≥30% (%) | ACS B25091 | Owner-occupied units with computed costs as a share of income | + | 30.82 (13.08) | 29 | 0.051 | 0.037 |
| Social risk (composite) | CDC PLACES: loneliness, food-stamp receipt, food insecurity, housing insecurity, utility shutoff threat, lack of reliable transportation | Adults aged ≥18 years | + | 15.02 (7.30) | 12 | 0.103 | 0.028 |

Notes: ACS, American Community Survey 2020–2024 five-year estimates; CDC PLACES, 2025 release of model-based adult crude-prevalence estimates; COPD, chronic obstructive pulmonary disease; PCA, principal components analysis; RF, random forest; SD, standard deviation. Each PLACES composite is the arithmetic mean of its available component measures. Means and SDs are unweighted across tracts with available data before imputation (n = 2,145–2,172 of 2,181). Missing values were replaced with statewide medians for scoring; tracts with any imputed input were excluded from Need ranking. Direction indicates orientation before standardization; median household income was reversed so that higher values indicate greater need. PCA weights are the primary weights, derived from absolute loadings on the two retained components (eigenvalues 5.61 and 2.57; 58.4% of variance) weighted by explained variance and normalized to sum to one. RF weights were used only in sensitivity analyses (Supplementary Methods S2).

**Table S2.** Resource Index input layers, availability units, travel specifications, and weights

| Layer | Source | Availability unit (weight) | Availability locations, n | Travel mode, catchment | PCA weight |
| --- | --- | --- | --- | --- | --- |
| 1. Licensed facilities | New Jersey Department of Health licensed-facility inventory (hospitals and other licensed facility types) | Facility location (1) | 1,436 | Drive, 20 min | 0.202 |
| 2. Health centers | HRSA health-center service delivery and look-alike sites; active New Jersey sites | Site (1) | 165 | Drive, 20 min | 0.135 |
| 3. Nursing homes | CMS nursing home provider records | Facility (1) | 348 | Drive, 20 min | 0.174 |
| 4. Other CMS facilities | CMS hospital, home-health, hospice, long-term-care hospital, and inpatient-rehabilitation facility records (address-geocoded) | Facility (1) | 199 | Drive, 20 min | 0.197 |
| 5. Transit stops | NJ Transit bus and rail stops, static GTFS feeds | Stop (1) | 16,796 | Walk, 15 min | 0.103 |
| 6. Primary-care clinicians | CMS Doctors and Clinicians records in family practice, general practice, geriatric medicine, internal medicine, and preventive medicine | Practice address (number of clinician records; 11,650 in total) | 2,568 | Drive, 20 min | 0.189 |

Notes: CMS, Centers for Medicare & Medicaid Services; GTFS, General Transit Feed Specification; HRSA, Health Resources and Services Administration; PCA, principal components analysis. Administrative facility, HRSA, transit, and road-network snapshots were downloaded on May 29, 2026. Counts are reported by source layer and unit of availability rather than as a combined total of unique institutions or clinicians. Facilities appearing in more than one source were retained in to their respective layers; address-based CMS records were consolidated into unique locations within each source before geocoding. Demand in every layer was the population aged 65 or older at each internal point in each tract. Accessibility values were capped at the statewide 99th percentile, transformed as log $(1 + A)$, and standardized prior to weighting. A single component was retained (eigenvalue 3.68; 61.3% of variance). Availability was measured as listed locations and clinician records; bed capacity, staffing, appointment availability, and service quality were not measured.

**Table S3.** Contextual aging-service listings identified by natural-language and rule-based extraction

| Characteristic | n |
| --- | ---: |
| *Extraction* | |
| Candidate listings extracted (unique addresses) | 42 |
| Geocoded to an address match | 37 (88.1%) |
| Assigned to a New Jersey census tract | 37 |
| Census tracts with at least one listing | 29 |
| *Source of tract-assigned listings* | |
| Ocean County consumer resource directory (PDF) | 21 |
| New Jersey Area Agency on Aging county office listings (web page) | 16 |
| *Service type (keyword-inferred)* | |
| Senior center | 7 |
| Office on aging | 4 |
| Health clinic | 1 |
| Nutrition or meal service | 1 |
| Information and referral | 1 |
| Other aging service | 23 |

Notes: Listings were identified by street-address pattern matching, organization-name extraction with spaCy named-entity recognition, and keyword-based service-type classification. Because coverage was concentrated in Ocean County and otherwise limited mainly to one Area Agency on Aging office per county, these records were used only for quality assurance and contextual review and were not included in the Resource Index.

**Table S4.** County summary of index scores, mismatch tracts, and Priority clusters

| County | Tracts (jointly eligible) | Population aged ≥65 | Mean Need | Mean Resource | Mean Priority | Within-tract mismatch | Neighborhood mismatch | Gi* hot spots, n (%) | Local Moran high–high |
| --- | ---: | ---: | ---: | ---: | ---: | ---: | ---: | ---: | ---: |
| Atlantic | 74 (72) | 54,842 | 41.2 | 56.3 | 37.4 | 5 | 9 | 19 (26.4) | 17 |
| Bergen | 203 (203) | 175,043 | 27.3 | 41.4 | 38.0 | 0 | 0 | 13 (6.4) | 13 |
| Burlington | 117 (112) | 85,705 | 30.6 | 47.0 | 36.5 | 5 | 5 | 14 (12.5) | 13 |
| Camden | 129 (127) | 87,194 | 37.1 | 63.8 | 29.5 | 1 | 3 | 9 (7.1) | 7 |
| Cape May | 33 (32) | 28,008 | 35.1 | 30.2 | 50.9 | 3 | 11 | 23 (71.9) | 18 |
| Cumberland | 42 (38) | 24,216 | 48.9 | 67.7 | 34.9 | 2 | 4 | 5 (13.2) | 5 |
| Essex | 211 (206) | 122,640 | 41.9 | 57.3 | 37.1 | 1 | 0 | 13 (6.3) | 11 |
| Gloucester | 69 (67) | 51,867 | 31.2 | 35.5 | 44.7 | 2 | 10 | 18 (26.9) | 18 |
| Hudson | 183 (178) | 90,793 | 34.9 | 41.1 | 43.3 | 4 | 10 | 49 (27.5) | 45 |
| Hunterdon | 30 (29) | 27,098 | 24.0 | 38.4 | 37.8 | 0 | 0 | 1 (3.4) | 1 |
| Mercer | 84 (83) | 61,557 | 34.4 | 53.7 | 34.5 | 1 | 0 | 0 (0.0) | 0 |
| Middlesex | 192 (184) | 140,558 | 30.3 | 44.2 | 38.2 | 7 | 9 | 30 (16.3) | 28 |
| Monmouth | 155 (149) | 123,370 | 28.5 | 42.3 | 38.2 | 2 | 5 | 7 (4.7) | 7 |
| Morris | 110 (109) | 93,627 | 23.1 | 38.6 | 37.1 | 1 | 2 | 13 (11.9) | 13 |
| Ocean | 145 (140) | 148,007 | 36.4 | 37.5 | 46.8 | 14 | 30 | 54 (38.6) | 51 |
| Passaic | 120 (118) | 82,632 | 41.8 | 47.1 | 43.9 | 1 | 1 | 29 (24.6) | 29 |
| Salem | 25 (22) | 12,459 | 38.1 | 31.6 | 51.9 | 3 | 7 | 16 (72.7) | 16 |
| Somerset | 74 (72) | 59,537 | 23.9 | 38.8 | 37.5 | 0 | 0 | 1 (1.4) | 1 |
| Sussex | 42 (41) | 27,656 | 27.3 | 26.4 | 48.1 | 1 | 2 | 21 (51.2) | 20 |
| Union | 120 (116) | 87,277 | 35.9 | 46.1 | 40.7 | 3 | 5 | 27 (23.3) | 27 |
| Warren | 23 (23) | 21,672 | 31.7 | 39.3 | 42.4 | 0 | 1 | 5 (21.7) | 5 |

| County | Tracts (jointly eligible) | Population aged ≥65 | Mean Need | Mean Resource | Mean Priority | Within-tract mismatch | Neighborhood mismatch | Gi* hot spots, n (%) | Local Moran high–high |
| --- | ---: | ---: | ---: | ---: | ---: | ---: | ---: | ---: | ---: |
| **New Jersey** | **2,181 (2,121)** | **1,605,758** | **33.5** | **45.6** | **39.4** | **56** | **114** | **367 (17.3)** | **345** |

Notes: Mean scores are unweighted means across jointly rank-eligible tracts. Within-tract mismatch: Need at or above its 75th percentile and Resource at or below its 25th percentile. Neighborhood mismatch: significant high-Need/low-neighbor-Resource bivariate local Moran quadrant. Gi* hot spots and local Moran high–high clusters of Priority use unadjusted permutation $p \leq 0.05$ (999 permutations, Queen contiguity); percentages are of jointly eligible tracts in the county. Mismatch and cluster counts are restricted to jointly eligible tracts.

**Table S5.** Census tracts meeting both the within-tract and neighborhood mismatch definitions (n = 30)

| County | Census tract | GEOID | Population aged ≥65 | Need | Resource | Priority | Priority rank |
| --- | --- | --- | ---: | ---: | ---: | ---: | ---: |
| Atlantic | 106 | 34001010600 | 840 | 43.5 | 15.0 | 66.8 | 64 |
| Atlantic | 108 | 34001010800 | 681 | 42.6 | 24.3 | 59.9 | 151 |
| Atlantic | 116 | 34001011600 | 1,500 | 43.2 | 0.7 | 76.2 | 13 |
| Cape May | 201.02 | 34009020102 | 704 | 50.7 | 32.5 | 59.8 | 155 |
| Cape May | 205 | 34009020500 | 355 | 59.1 | 19.5 | 74.3 | 18 |
| Cape May | 217.01 | 34009021701 | 880 | 45.3 | 30.4 | 57.6 | 191 |
| Cumberland | 101.01 | 34011010101 | 576 | 41.6 | 8.3 | 70.0 | 37 |
| Cumberland | 102 | 34011010200 | 1,011 | 47.5 | 4.6 | 76.5 | 12 |
| Gloucester | 5004 | 34015500400 | 954 | 44.4 | 24.4 | 61.0 | 135 |
| Hudson | 109 | 34017010900 | 482 | 52.6 | 27.4 | 64.5 | 84 |
| Hudson | 116 | 34017011600 | 836 | 45.8 | 18.2 | 66.2 | 67 |

| County | Census tract | GEOID | Population aged ≥65 | Need | Resource | Priority | Priority rank |
| --- | --- | --- | ---: | ---: | ---: | ---: | ---: |
| Middlesex | 38.02 | 34023003802 | 363 | 58.3 | 29.1 | 67.2 | 60 |
| Middlesex | 82.04 | 34023008204 | 3,034 | 58.7 | 30.1 | 66.8 | 63 |
| Middlesex | 82.05 | 34023008205 | 3,168 | 54.2 | 21.2 | 69.8 | 39 |
| Middlesex | 82.07 | 34023008207 | 2,236 | 53.9 | 0.0 | 83.9 | 6 |
| Monmouth | 8100.02 | 34025810002 | 1,626 | 52.8 | 30.0 | 62.9 | 107 |
| Morris | 403.01 | 34027040301 | 2,586 | 56.7 | 0.0 | 85.8 | 5 |
| Ocean | 7200.01 | 34029720001 | 1,745 | 49.9 | 10.5 | 74.1 | 19 |
| Ocean | 7201.02 | 34029720102 | 2,709 | 62.4 | 23.4 | 73.9 | 20 |
| Ocean | 7201.04 | 34029720104 | 1,979 | 62.7 | 32.9 | 67.7 | 54 |
| Ocean | 7201.06 | 34029720106 | 1,762 | 55.8 | 19.2 | 72.3 | 24 |
| Ocean | 7225 | 34029722500 | 804 | 46.0 | 14.0 | 69.1 | 44 |
| Ocean | 7280.03 | 34029728003 | 285 | 57.0 | 22.0 | 71.2 | 27 |
| Ocean | 7280.04 | 34029728004 | 138 | 45.3 | 19.5 | 64.9 | 76 |
| Ocean | 7312.03 | 34029731203 | 1,703 | 63.7 | 18.8 | 77.9 | 11 |
| Ocean | 7312.04 | 34029731204 | 3,088 | 65.2 | 31.8 | 70.1 | 35 |
| Ocean | 7340.05 | 34029734005 | 2,965 | 47.8 | 23.3 | 64.0 | 91 |
| Ocean | 7391 | 34029739100 | 1,316 | 65.6 | 18.7 | 79.2 | 8 |
| Sussex | 3729 | 34037372900 | 925 | 43.3 | 11.8 | 68.8 | 48 |
| Union | 398.01 | 34039039801 | 478 | 52.3 | 20.7 | 68.8 | 45 |

Notes: Tracts are listed by county and GEOID. Priority rank is among the 2,121 jointly rank-eligible tracts (1 = largest relative need–resource deficit). Scores are relative screening measures on separately scaled 0–100 indices and do not establish unmet need for individual residents.
